# Continuous cuffless monitoring of arterial blood pressure variations in healthy volunteers using a bimodal wearable experimental medical device

**DOI:** 10.64898/2026.11.30.26369352

**Authors:** Emma Villeneuve, Pierre Blandin, Rémi Gerbelot, Loïc Auclair, Robinson Prada, Julie Rindone, Marine Mastrosimone, Caroline Sandre-Ballester, Marion Coquand-Gandit, Olivier Ormezzano, Daniel Anglade

## Abstract

**Objective:** Our aim was to develop a robust technology using electrocardiography (ECG) and photoplethysmography (PPG) measurements to estimate blood pressure (BP) in the context of continuous monitoring during various daily activities.

**Method:** This feasibility study presents the performance of continuous BP estimation using a custom-made system providing access to raw ECG and radial PPG data, sampled at 1 kHz. We used an original protocol with different exercises to obtain a wide range of BP values: static and dynamic exercises, mental arithmetic and guided relaxation. The system performance was compared with a reference system for continuous non-invasive BP measurement and evaluated using the root mean square error (RMSE) of the model prediction, and using Bland Altman analysis.

**Results:** Data from 18 healthy volunteers (50% female, age 19 to 64) yielded 53966 heartbeats. The percentage of selected beats used for the model gives an overall selection rate of 61.5%.

For the entire data set, with individual initial BP calibration, the mean RMSE obtained was 9.2 mmHg over the range [45-120] mmHg for diastolic pressure and 14.9 mmHg over the range [90-195] mmHg for systolic pressure. For typical BP values, the estimation performance improves: RMSE decreases to 13.4 mmHg for systolic in the range [110-160] mmHg and reaches 8.0 mmHg for diastolic in the range [60-90] mmHg.

**Conclusions:** These promising initial results hold out the prospect of continuous cuffless BP monitoring. They need to be confirmed through studies involving a larger number of volunteers in a less controlled setting.

## 1. Introduction

Blood pressure (BP) measurement is an essential part of medical practice, but despite this ubiquity, devices for measuring BP are not entirely satisfactory [1,2].

The most reliable measurement of BP is performed invasively with an arterial line, even if some corrections are necessary [3]. This measurement gives direct access to continuous central pressure values, but the invasiveness of the technique restricts its use to fairly serious medical diagnoses.

The most widely used devices are cuff-based. According to the European Society of Hypertension (ESH) and European Society of Cardiology (ESC) hypertension guidelines, diagnosis of hypertension should rely on repeated BP measures, based on upper-arm cuff devices, using either auscultatory or oscillometric methods. These systems also remain the gold standard for evaluating other technological developments [4] Despite its clinical value, this measurement method has numerous shortcomings.

These devices operate intermittently under static conditions. This greatly limits their use for regular measurements in daily life, especially in the assessment and diagnosis of hypertension. Moreover, measurements are taken over a time window of several heartbeats. As a result, these systems do not take into account the dynamic behavior of arterial pressure waves, and are unable to track BP changes in response to the physical or mental demands of everyday life. Cuff use can also introduce errors. In fact, incorrect positioning on the arm or using a cuff that does not fit the size of the arm can lead to measurement errors. Moreover, compression of the limb can create anxiety or discomfort which impacts on measurement, particularly during sleep [5].

To overcome these limitations, a great deal of effort has gone into developing new cuffless BP measurement devices in recent years. With these non-inflationary systems, the user gains in comfort and ease of use. Regular measurements during daily activities and at night can then be envisaged. These methods also enable high-frequency, or even continuous, measurements. This may be extremely useful for monitoring patients in intensive care units or during anesthesia. High-frequency monitoring is also necessary when monitoring transient conditions affecting pressure (arrhythmia, hypotension, etc.) [6]. Technological solutions using a variety of modalities have been proposed [7] we can mention in a non-exhaustive way, pressure sensors [8], sound [9], ultrasound [10], bioimpedance [11], facial video processing [12].

In this landscape, photoplethysmography (PPG) plays an important role [13]. It is based on measuring optical absorption, which is related to the blood volume present in the optically probed zone. PPG is used to design simple sensors that can be used at different measurement sites: wrist [14], chest [6, 15], finger [16], ear [17], neck [18]. In addition, other parameters such as oxygen saturation are accessible [19]. PPG BP measurement is performed indirectly, using two main methods: i) Pulse Wave Analysis (PWA), based on an analysis of pulse wave morphology [20,16]; ii) Pulse Arrival Time (PAT) measurement, a characteristic pulse-wave propagation time linked to arterial pressure [21]. PAT measurement necessarily implies a second measurement of cardiac activity, performed by ECG. Some solutions combine the two methods in an attempt to improve performance [6,22].

Generally speaking, these new cuffless solutions are very promising, but in their current state are not satisfactory [23,24,25]. First, validation protocols for cuff systems (AAMI/ESH/ISO Universal Standard - ISO 81060-2: 2018) are not adapted to cuffless systems [4,24] and the suitable validation methods for these systems are new and not yet widely adopted [23], (ISO 81060-7). In addition, there are questionable levels of performance [26,27,28] for methods that provide indirect access to BP, such as PPG. Indeed, the heavy burden of data processing and learning should not obscure the fact that the physiological information of interest must be contained in the recorded signals.

The aim of our work is to develop sensors, systems and methods for the measurement of physiological parameters that are reliable, robust and representative of the physiology of a human being. In this paper, we report on the first results obtained in estimating beat-to-beat BP values with an in-house system measuring at high cadence a PAT between ECG and PPG, and morphological features from PPG pulse wave analysis. We set up an exercise protocol enabling each volunteer to modulate BP over a wide range. Particular care was taken in acquisition (sensor positioning), data processing (signal quality) and pressure prediction (model learning) to limit the pitfalls identified in the literature.

## 2. Methods

### a. Clinical trial and protocol

This prospective study (NCT05393401) was conducted in the dedicated research laboratory (CEA-Leti Clinatec) of Grenoble Hospital (CHU Grenoble Alpes) from January 2022 to March 2023. The study was approved by the Review Board of the Clinical Committee (CPP SM I; n° SI 2022-A00123-40). Informed consent was obtained from all participants prior to enrollment, and the study was conducted in accordance with the Declaration of Helsinki, Good Clinical Practice guidelines, and applicable national laws and regulations. Inclusion criteria were healthy volunteers, age between 18 and 65 years and body mass index (BMI) less than 30. Exclusion criteria were a difference in Systolic BP (SBP) of more than 10 mmHg between the two upper extremities and any medical reason leading to a change in BP.

Each subject underwent a medical assessment to determine their eligibility, ultrasound-based arterial detection, placement of the prototype and reference sensors, and phototype estimation using the Fitzpatrick scale [29].

Physical activity was limited to 30% of the maximum heart rate (HR). The sequence of activities was as follows: initial rest, static and dynamic strength exercises using a Pilates fitness ring, standardised mental arithmetic [30,31],10 minutes of guided relaxation and wall sit exercise. The active phases of each stage lasted 3 minutes and were followed by 3 minutes of rest.

### b. Data collection

Throughout the experiment, PPG and ECG raw signals were recorded (sampling frequencies: 1 kHz and 250 Hz, respectively) with a home-made autonomous multi-sensor acquisition platform. The PPG reflectance sensor characterized by a wavelength of 810 nm and a source-detector distance of 5.4 mm, was placed on the radial artery at the wrist, the location of which was determined using an ultrasound scanner (U-Lite Sonoscanner, Paris, France). To ensure good signal quality, the light source power was adjusted for each volunteer according to individual skin characteristics. Our platform integrates a 3-lead ECG with classical electrode placement.

As a reference, we used a CE-marked medical-grade system that provides continuous BP from a non-invasive finger cuff (ClearSight^®^, Edwards Lifesciences, Irvine, CA).

### c. Signal processing

The PAT was determined as the time difference between the R-peak of the ECG and a fiducial point of the PPG wave [32].

The peaks of the ECG R waves were detected using Pan-Tompkins QRS algorithm [33] and the signal is then segmented into heartbeat windows.

After beat segmentation, high-quality PPG windows were selected based on signal to noise ratio and peak height consistency. The fiducial point, was identified as the intersection of the horizontal tangent at the base and the tangent at the highest slope point [34].

### d. Input features

In addition to the PAT, nine features were calculated for each heartbeat to characterize the PPG morphology: 1) time to the foot and 2) time to the peak of the PPG pulse, 3) PPG value at the foot and 4) PPG value at the peak of the pulse, 5) amplitude of the pulse, 6) modified Normalised Pulse Volume (mNPV), 7) product of heart-rate and mNPV, 8) pulse width at 10% of the peak height, and finally 9) ratio between the pulse width at 10% during the diastolic phase over the pulse width during the systolic phase,[35].

To incorporate ECG information, we added the instant HR, and the relative HR (variation with respect to the initial value).

Finally, we included subject’s BMI, and age as constant parameters in the model.

Regarding the target variable, BP was calibrated at baseline by the subject’s initial reference BP [36].

### e. Blood pressure estimation

To estimate the cuffless BP from the features, the machine learning Adaboost regressor [37], was selected for its promising performance in the existing literature [38]. Separate Adaboost models were trained for SBP and Diastolic BP (DBP).

The model’s performance was evaluated using RMSE and the Bland-Altman method [39] to estimate mean bias and standard deviation. Cross-validation with the GroupKFold [40] assessed generalization error, ensuring no data leakage and providing realistic performance estimates [40,41,42]. The RMSE was averaged over six folds. Due to the limited number of subjects, performance was not assessed on a separate test dataset [40].

## 3. Results

### a. Study participants and data pre-processing

18 healthy subjects (9 Females/9 Males), with a median age 36.5 years [19; 64], with a median BMI of 22.1 kg/m2 [18.7; 27] were recruited (Table 1). The subjects’ phototype was between 2 and 4 on the Fitzpatrick scale [1;6] [29].

**Table 1:**
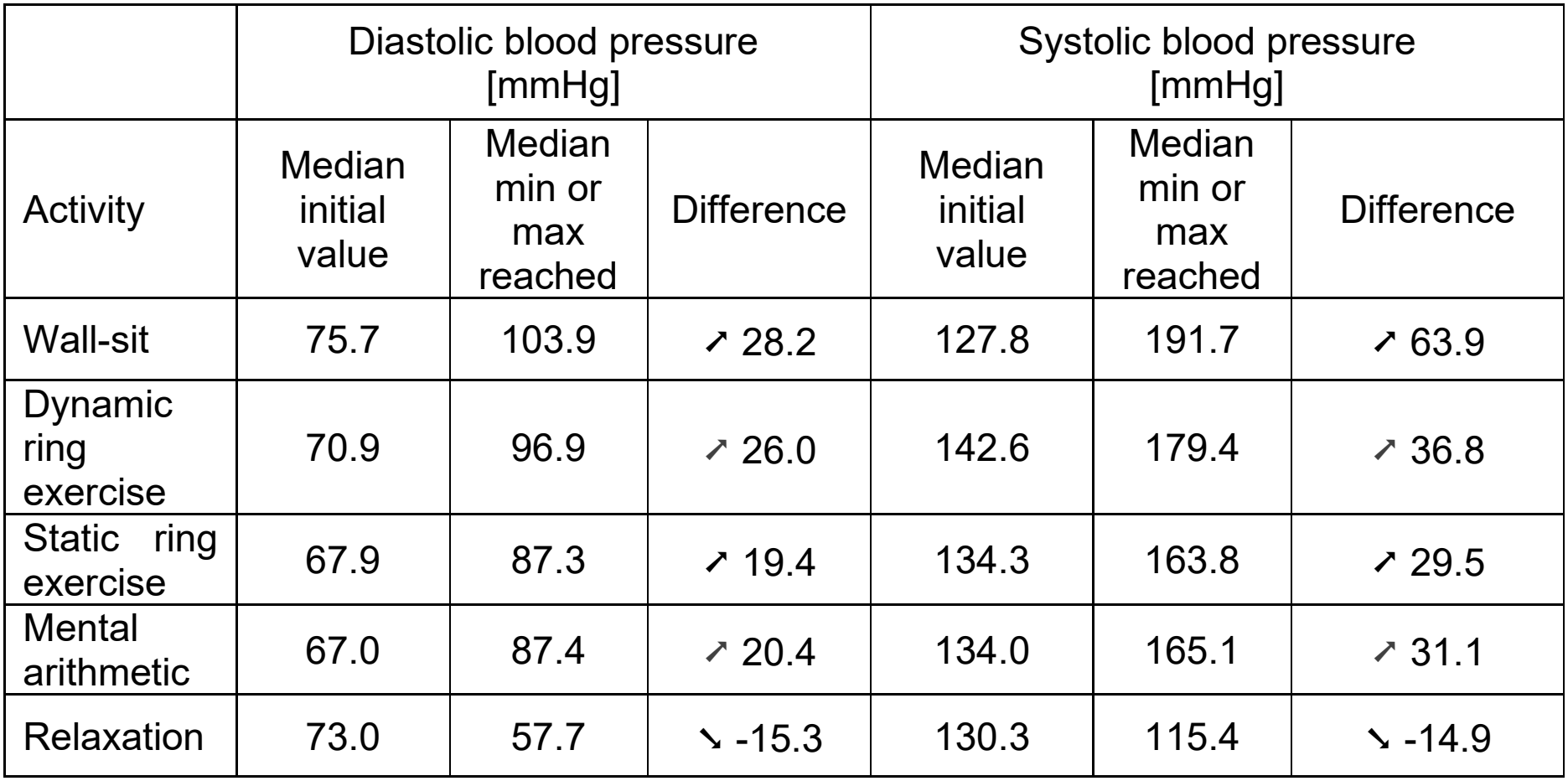
Blood pressure extrema and variations during activities. The extremum during the activity is the furthest point from the initial value, so either the minimum (for relaxation only) or the maximum (for all other activities). The difference is computed between the median initial value and the median extremum. Medians are computed over subjects.

Over the entire data collection, 55223 heartbeats were detected. Concerning reference BP measurement, considering that extreme values are questionable, 53966 beats were kept for the analysis. We then removed the DBP and SBP values corresponding to the first extreme percentiles. For SBP, we recorded values from 100 to 193 mmHg, and for DBP, the values are between 49 and 106 mmHg.

With our home-made system, after pre-processing signals and removing outliers, 33986 beats were selected based on ECG and PPG quality criteria.

### b. Activities and BP variation

The clinical trial protocol was built as a mixture of rest, physical and mental activities. Table 1 shows the median initial values of BP at the start of each activity, and then the median minimum or maximum values reached during the activity. There was an increase in both the SBP and DBP during all active periods (wall-sit, dynamic and static ring, and mental arithmetic). The strongest increase was achieved with the wall-sit exercise where the difference between the median initial value and the median maximum is 64 mmHg for SBP, 28 mmHg for DBP. The dynamic ring exercise had also a visible effect, with an increase of 37 mmHg and 26 mmHg for the SBP and the DBP, respectively. The static ring exercise and the mental arithmetic induced a moderate increase in BP, close to 30 mmHg for SBP and 20 mmHg for DBP. On the contrary, the relaxation period allowed a decrease of 15 mmHg for SBP and DBP.

### c. BP estimation

Figure 1 shows the Bland-Altman diagram for the estimated DBP and SBP, each dot corresponding to one heartbeat.

**Figure 1.**
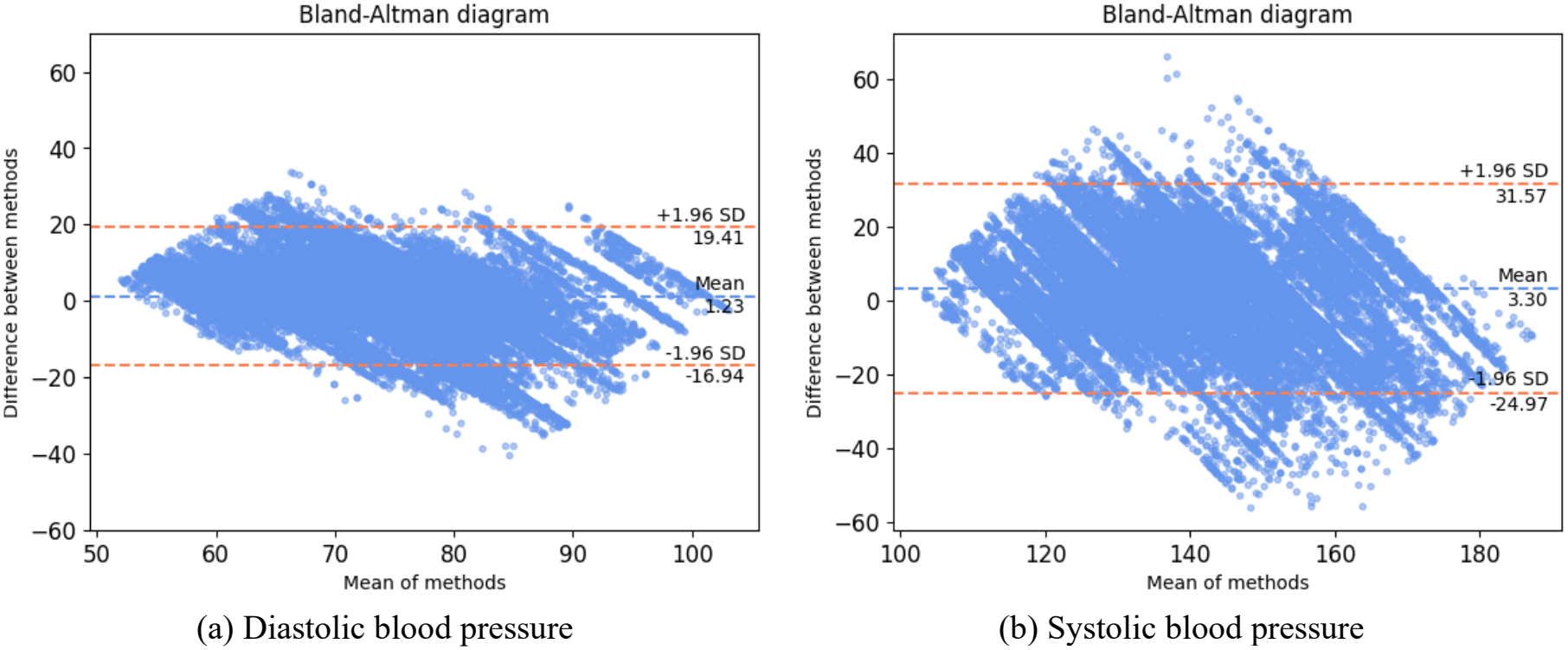
Bland-Altman diagram: difference between the estimated and the measured blood pressure, as a function of the average of the estimated and the measured BP.

Table 2 shows the performances of BP estimation. Considering the entire dataset, the mean RMSE computed by cross-validation is 14.9 mmHg for SBP and 9.2 mmHg for DBP. The individual initial BP calibration significantly reduces the estimation error: without calibration, the RMSE is 16.7 mmHg for systolic and 12.8 mmHg for diastolic.

**Table 2:** Performances of blood pressure estimation, either evaluated on the whole dataset or on some given intervals or types of activities. The calm activities are the initial rest and the guided relaxation. The moderate physical and mental activities are the static ring exercise and the mental arithmetic. The intense physical exercises are the wall-sit. The RMSE is averaged over the 6 cross-validation folds.

|  | Proportion in data | Proportion valid beats | Diastolic BP RMSE [mmHg] | Systolic BP RMSE [mmHg] |
|---|---|---|---|---|
| All BP values | 100% | 57% | 9.2 | 14.9 |
| All BP values (without individual initial BP calibration) | 100% | 57% | 12.8 | 16.7 |
| **Higher BP values**<br>DIA ≥ 90 mmHg<br>SYS ≥ 160 mmHg | 9%<br>12% | 54%<br>45% | 14.5<br>- | -<br>22.0 |
| **Typical BP values**<br>DIA in [60 ; 90]<br>SYS in [110 ; 160] | 78%<br>84% | 57%<br>60% | 8.0<br>- | -<br>13.4 |
| **Lower BP values**<br>DIA < 60 mmHg<br>SYS < 110 mmHg | 13%<br>4% | 62%<br>63% | 11.6<br>- | -<br>26.8 |
| Calm activities | 40% | 67% | 7.8 | 13.9 |
| Moderate exercises | 28% | 63% | 8.1 | 12.0 |
| Intense exercises | 30% | 47% | 10.8 | 17.6 |

In this dataset, 84% of SBP values are within the interval [110; 160] mmHg and can be estimated with a RMSE of 13.4 mmHg. Similarly, 78% of DBP values are within the interval [60;90] mmHg and can be estimated with a RMSE of 8.0 mmHg.

For higher BP values, the estimation performances deteriorate with a RMSE of 22.0 mmHg for systolic and 14.5 mmHg for diastolic. For lower values, the RMSE are also worse with 26.8 mmHg for SBP and 11.6 mmHg for DBP.

As illustrated on Figure 2, we can estimate both SBP and DBP at the level of the heartbeat for the entire sequence (around 80 min).

**Figure 2.**
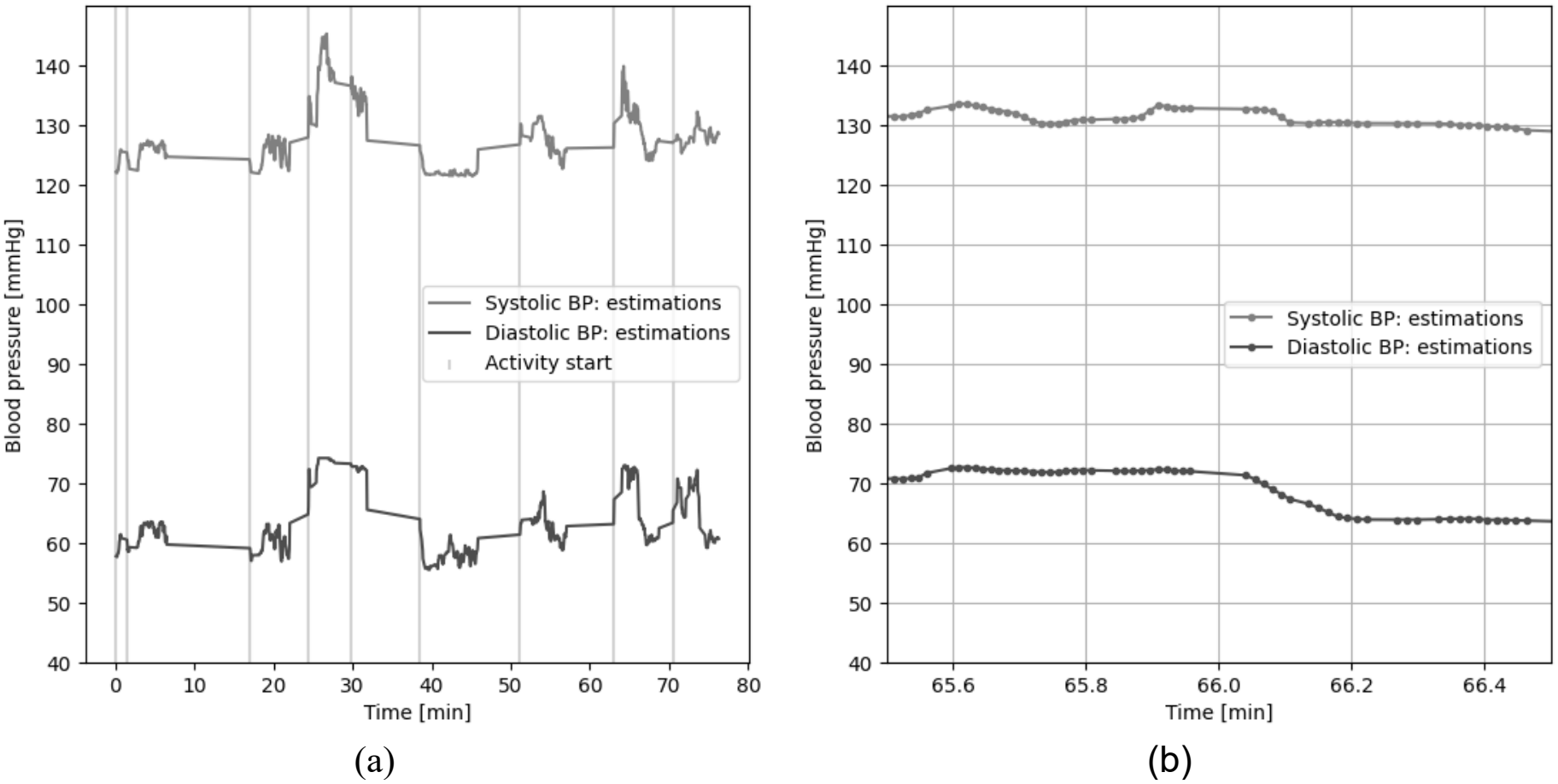
(a) Continuous estimation of BP evolution during the entire sequence for volunteer 14 (test, initial rest, initial rest on the other side, wall-sitting, recovery, guided relaxation, static strength exercise using a Pilates fitness ring, standardised mental arithmetic, and dynamic ring exercise). (b) 1-min focus on recovery after mental arithmetic. Each point corresponds to a 10s rolling average when the estimation is possible.

### d. BP estimation performance during activities

The Table 2 also shows the evaluation of the influence of activity intensity on the signal exploitability and on the BP estimation performance. The collected dataset was divided into three levels of activity intensity from calm to intense. During calm activities (initial rest and relaxation), the proportion of valid beats is the highest at 67%. On the opposite, the signal quality is deteriorated during intense exercise (wall-sit and dynamic ring exercise), with only 47% of valid beats. In that case, the RMSE for both SBP and DBP increases, making the estimation less reliable.

## 4. Discussion

One well-known issue when measuring pulse waves using PPG is that the higher the phototype, the more light is absorbed by the skin tissue. Ries et al. [43] have measured a signal quality reduction, when PPG is used to measure blood oxygen saturation. In our study, the percentage of recognized pulse waves slightly decreased with higher Fitzpatrick skin types (61.7% for type 2 to 60.8% for type 4). Our measurement system, with light source calibration maintained relatively good signal quality for all skin phototypes. This optimization should be tested for higher Fitzpatrick types.

Despite the differences in signal quality according to phototype reported by some authors, they usually conclude that these biases have low clinical relevance, whether in the measurement of oxygen saturation from the PPG signal [44] or in the estimation of BP by PPG, which does not exceed 1 mmHg regardless of skin phototype [45].

A key validating condition for cuffless BP estimation is that it should track individual BP variations that’s why estimated BP over a wide range of variations. The systolic range was twice as wide as the diastolic range. As expected, each exercise produced some changes in BP, as verified by the Clearsight® measurements. Every physical exercise led to a significant rise in BP and static and mental exercises produced comparable variations in BP. The wall-sit produced a greater increase in BP. At least, we found that SBP rose more than DBP during exercise, whereas SBP and DBP decreased in the same way during relaxation time.

As experts point out [25], one limitation of cuffless devices is the difficulty of determining whether they remain accurate in circumstances that modify vascular tone and compliance. Even short-term physiological changes affecting the relationship between BP and pulse transit time (PTT) can contribute to a loss of accuracy. In our study, we tested the accuracy of the devices during various physiological modifications: 1) dynamic exercise, which raises SBP, with a moderates increase in DBP, due to the vasodilation of muscular arteries [46,47,48]; 2) static exercise, where the vasodilation of muscular arteries is counteracted by the effect of muscular compression, which modifies both diastolic and systolic arterial response in the same way [49]; 3) mental arithmetic, where the increase in BP is due to the activation of sympathetic system associated with stress [50]. Finally, during relaxation, both SBP and DBP decrease, reflecting the fall in sympathetic activation.

Thanks to our estimation algorithm, we were able to track changes in BP over time during these various modifications and tests, thus demonstrating the feasibility of using it to track even slight changes in BP during continuous use. Estimation of both SBP and DBP pressure by our process in this study show similar improvement despite different mechanisms at work in each of these conditions.

Our BP estimation performance is close to the Association for the Advancement of Medical Instrumentation (AAMI) standards for BP monitors [23]. For typical pressure values, we reach a RMSE of 8 mmHg for DBP, and 13.4 for SBP. Bland Altman diagram (fig 2) shows a bias (mean error) small and positive, so BP tends to be slightly over-estimated.

One of the aims of our protocol was to obtain a wide range of BP values, in order to test accuracy for elevated values. Indeed, the neural mechanisms for regulating BP are modified as the BP increases [47]. Consequently, the algorithms used to estimate BP from the pulse wave must be tested at extreme values to increase robustness of the model. This need is underlined by the literature reviews that assess the limitations of BP estimation from PPG data, and by the recommendations of the ESH or ISO [23].

However, this performance varies with the level of the pressure values. The performance of BP estimation calculated on these high values alone shows a slight deterioration, with an increase in the RMSE to 22.0 mmHg for systolic and 14.5 mmHg for diastolic. This drop in performance is probably due to poorer signal quality, since only 45% of the beats collected could be used, and because it is mainly trained on typical values. As expected, there are fewer points and more variability in the highest values The choice of reference (Clearsight system) also affects this performance. This method of BP measurement was chosen because it provides continuous, noninvasive measurement. However, it has known limitations: while it offers good accuracy for measuring the average value, its accuracy is lower for systolic and diastolic measurements. Our portable measurement system can be used in a different environment, with a different reference measurement.

The RMSE is also lower on diastolic values than on systolic values. Such difference may be due to a systolic variation range almost twice as wide as the diastolic range. It is interesting to note here that, with conventional cuffs, diastolic and systolic values are deduced linearly from the mean measured value, so their RMSEs are linked. In our case, with systolic and diastolic pressure estimated separately, the RMSEs are not equivalent.

We also examined how activities affect BP estimation performance. While intense exercises resulted in less usable data due to slight arm movements, rest and relaxation conditions – similar to current BP measuring devices – allowed for BP estimation in 2/3 of the beats. For intense exercises with static arms, we can estimate BP for just under half the beats. But Continuous BP measurement can be improved by using sliding averages over a short period of time.

Calibration remains crucial for cuffless BP estimation. In this study, we calibrated BP values individually for each volunteer, using the initial Clearsight^®^ measurements. Without calibration, model performance was significantly poorer. A larger training database might also improve estimation performance with calibration. Finally, this study and the protocol followed do not allow us to assess the long-term stability of calibration.

At best, up to 80% of collected signals were usable for BP estimation, posing challenges for continuous beat-to-beat estimation. However, the production of a continuous beat-to-beat measurement can be partly based on interpolation of measurements over a short period (about few seconds), the probability of a significant change in BP occurring over a short interval is low. Data loss refer to poor quality ECG and PPG signal. PPG loss of quality refer to the sensor placement. Despite using an ultrasound scanner to guide sensor placement on arterial site, we lost at least 20% of the PPG signal. Improvement of beat-to-beat analysis may require hardware modification. We work in our institution on some hardware improvement, especially to incorporate a multi-source and multi-detector optical solution to be more robust to positioning.

The data processing solutions we propose are also fully compatible with embedded computing. Specifically, external computation will be needed to perform the model learning phases, which call for huge datasets and a lot of processing power. However, the system is intended to embed the trained model, with estimation durations being compatible with the HR.

## 5. Conclusion

In conclusion, our experimental device can accurately estimate continuous BP measurements from ECG and PPG pulse wave measurements after initial calibration. This device could easily be integrated into a simple, portable device to enable continuous BP measurement during various daily activities. However, before this can be done, its effectiveness must be confirmed on a larger group of people, including those with pathologies that may affect BP values, and in a less controlled setting, at home.

## Data Availability

All data produced in the present study are available upon reasonable request to the authors

## Acknowledgements

We would like to thank Alexandre Delalleau and the CEA-Leti internal Medical Devices Platform, who provided us with a great deal of help in constructing the clinical trial and certifying the device used. We would also like to thank the Grenoble University Hospital Clinical Research Department for their contribution to the construction and monitoring of this protocol. Robin Lizut took part in the development of the algorithmic pipeline used to estimate BP during his end-of-study internship. Thomas Costecalde provided support for the smooth running of the clinical trials. Nicolas Aubert was involved in the use and follow-up of commercial reference medical devices.

## Funding

CEA-Leti is a Carnot institute. This work was supported by the French ANR via Carnot funding.

## Notes

### Competing Interest Statement

The authors have declared no competing interest.

### Clinical Trial

NCT05393401

### Author Declarations

The study (NCT05393401) was approved by the Review Board of the Clinical Committee CPP SM I; SI 2022-A00123-40

